# A foundation model for generalizable hematologic embeddings of the complete blood count

**DOI:** 10.64898/2026.12.13.26370345

**Authors:** Ya-Lin Chen, Akshay Ashok Nair, Cindy Zhang, Fabienne Lucas, Jennifer Hadlock, Brody H Foy

## Abstract

**Introduction:** The complete blood count (CBC) is one of the most widely performed medical tests worldwide, with readouts such as white cell, red cell, and platelet counts used to inform care in nearly all areas of medicine. These values are typically generated by hematology analyzers which use single-cell measurement techniques such as flow cytometry or impedance-based counting. Given this, CBC analyzers often capture rich measurements that are not directly used clinically. In this study, we aimed to determine whether CBC-derived single-cell data could be used for clinical prediction tasks, via development of a general-purpose CBC foundation model.

**Methods:** We trained a self-supervised foundation model for CBC-derived single-cell data, with retrospective data from a major US medical center. The flow cytometry data from each CBC sample was represented as a point cloud of blood cell events, from which the model could learn distributional associations through masked reconstruction and attention, alongside estimation of sample-associated clinical markers. This backbone model was used to generate hematologic embeddings for each CBC sample, which were then used for downstream forecasting of future clinical markers and patient outcomes. We benchmarked the foundation model approach against a baseline model using routinely reported CBC indices, as well as multiple recently developed supervised single-cell models.

**Results:** Our study included 542,115 samples from 189,188 patients across the University of Washington Medicine network. The foundation model generated accurate embeddings, with good reconstruction performance that improved as cell input size increased. When used for downstream forecasting tasks, including predicting the next CBC markers, predicting the concurrent non-CBC markers, general health outcome prognosis, and culture results, the foundation model significantly outperformed both the baseline model and directly supervised single-cell approaches, suggesting it learned generalizable, high-information hematologic state representations.

**Conclusion:** We successfully trained a general-purpose complete blood count foundation model. This model produced compact, high-information hematologic embeddings, that outperformed supervised direct prediction approaches for diverse clinical tasks. Collectively, these findings suggest that routine CBC singe-cell data can be used to enhance the predictive capacity of this routine blood test.

## Introduction

The complete blood count (CBC) is one of the most common clinical tests worldwide^1^. Routine CBC indices, such as white blood cell counts, mean red cell volume, and bulk hemoglobin levels, summarize complex blood cell populations into a small set of markers. Given this, samples with similar clinical markers may reflect different underlying hematologic states that are not apparent from count-based markers alone. Typically, if more detailed evaluation of the blood cell population is needed, samples are escalated to additional, and often more comprehensive workups, such as peripheral smear review or multicolor flow cytometry. However, usually these workups are only triggered after observation of CBC marker abnormalities. As such, only a subset of patients undergo this deeper phenotyping^2^, potentially obscuring early-stage pathologies.

However, modern CBC analyzers typically generate clinical markers through single-cell profiling via flow cytometry^3^, often capturing observations on >10,000 cells per sample Despite not being reported clinically, most CBC panels generate detailed and granular profiles of the underlying blood cell populations. Prior studies have shown that these detailed cellular distributions contain information beyond standard CBC indices, such as insights about red cell homeostasis^4^ and cross-lineage hematologic dynamics^5^. In recent work, we showed how more detailed profiling of these distributions can identify novel markers associated with major clinical outcomes^6^. For example, the 1% tail of the monocyte granularity distribution was associated with major adverse cardiovascular events, despite not being directly represented in conventional clinical CBC markers. This establishes that the underlying single-cell distributions of CBC may contain clinically valuable signals not captured in standard CBC markers.

Given this, we hypothesize that foundation models offer promise in converting these high-dimensional cellular distributions into compact representations of a patient’s hematologic system. Applications of foundation models in biology spans from imaging^7^, genomics^8^, waveform^9^, to patient-level clinical data^10^. Specific to flow cytometry, most of previous work focused on rich single-cell immunophenotyping data rather than the lower-dimensional, general-use CBC marker setting^11^. Specific to the CBC, Tozzo et al. showed how supervised learning on single-cell CBC data can provide diagnostic and dynamics insights^5^. Illustrating the flexibility of this CBC single-cell data, Kreuter et al., recently used self-supervised learning for CBC analyzer data represented as 2D projections, to improve prediction of iron deficiency^12^, showing transferability of these representations to prediction of sex and blood type. However, there is limited research that leverages the full potential of this CBC single-cell data, and it is currently unclear to what degree CBC cell distributions can support a general-purpose representation of hematologic state that transfers across diverse downstream clinical tasks. If well-defined and stable, such a representation could transform how the CBC is used, providing a much deeper fingerprint of a patient’s hematologic state that can be collected routinely at low cost.

Here, we present the development of a general-purpose CBC foundation model. We used a masked point-cloud autoencoder alongside auxiliary hematologic-marker predictions to generate compact, sample-level representations of each patient’s CBC single-cell data distributions. This model was trained using >500,000 CBC samples from patients at a major U.S. medical center. We then evaluated the performance of these embedding for prediction of future changes in CBC markers, correlation with concurrently ordered non-CBC tests and future diagnosis, benchmarking them against supervised single-cell models and baseline models of only clinical markers. Embeddings achieved superior performance across downstream tasks, with improvements driven by increased cellular input and optimized loss weighting. Differential performance across clinical outcomes suggests that future work should focus on identifying the clinical settings in which foundation models provide the greatest benefit.

## Methods

### Study design

This is a retrospective analysis of clinical CBC testing collected from the University of Washington Medicine, Seattle, U.S. This study was performed under a research protocol approved by the University of Washington Medicine Institutional Review Board, under a waiver of informed consent due to minimal risk.

### Study cohort

Flow cytometry files (.fcs file format) were collected for all clinical CBC samples analyzed at the University of Washington Medicine Montlake (UWM) laboratory, between April 1, 2024, and March 31, 2026. All samples were derived from Sysmex XN-10 analyzers. Each file contained one or more single-cell distributions (“channels”), spanning profiling of: white and nucleated red cells (WNR; available for 99.0% of samples), white cell differential populations (WDF; 60.7%), platelets (PLTC; 6.67%), and red cells and reticulocytes (RETC; 1.81%). Given their high data availability and broad leukocyte coverage, we focused model development on the WNR and WDF channels. Each channel contained four flow cytometry measurements of between 15 and 131,072 cells (median [IQR]: 9,093 [5,530-10,988]): forward scatter (FSC, correlated with cell size), side scatter (SSC, correlated with cellular complexity and/or granularity), side fluorescence (SFL, correlated with nucleic acid content), and forward scatter width (FSC-W, correlated with cell aggregation)^13^. Alongside the CBC markers and single-cell data, each file also contained a set of research markers calculated by the analyzer^3^. These markers (referred to as *cell population data* [CPD]) reflect broad summary features of the single-cell marker distributions (e.g., mean neutrophil forward scatter, etc.) and have been shown to be associated with patient outcomes, such as infections^14–16^, hematologic disorders^17–20^, and in general prognostic settings^21^. Samples contained between 5 and 30 CPD markers, dependent on which channels were analyzed (**Supplementary Table 1**).

For samples which were run through the analyzer multiple times, we retained the most recent run. We excluded any samples which were missing one of four core CBC markers: white cell count (wbc), red cell count (rbc), platelet count (plt), or red cell distribution width (rdw). We split the data into a foundation model training set (Apr-01-2024 to Mar-31-2025), and a downstream task evaluation set (Apr-01-2025 to Mar-31-2026). To prevent patient-level leakage, all patients in the training set were excluded from the evaluation set.

### Foundation model design

To build a flow cytometry foundation model, the model architecture has to account for an important structural property: *permutation invariance*. The ordering of cells within a sample’s FCS file is random, meaning that reordering of the cells should not alter the inferred representation. However, conventional machine learning and deep learning models do not typically encode this assumption, given other classical data sources such as imaging, do not have this property.

To develop a permutation-invariant foundation model, we adapted a point-cloud modeling framework designed for such unordered data^22^. Point-BERT^23^ and Point-MAE^24^ established self-supervised representation learning for point clouds, primarily in the context of 3D objects. In these approaches, an input point cloud is divided into overlapping local neighborhoods, analogous to image patches, and a subset of these neighborhoods are masked during training. A Transformer encoder then learns contextual representations that support prediction or reconstruction of the masked regions. We built on Predict Centers for Point Masked AutoEncoders (PCP-MAE), an extension of Point-MAE that addresses positional leakage during masked reconstruction^25^. In standard point-cloud masked autoencoders, directly providing the true centers of masked patches to the decoder can allow the model to reconstruct local geometry without learning informative encoder representations. PCP-MAE mitigates this shortcut by introducing a Predicting Center Module (PCM) that estimates the centers of masked patches and uses these predicted centers as decoder input. The model is trained with self-supervision to recover masked local neighborhoods, and the resulting embeddings can be transferred to downstream tasks such as segmentation and object recognition^24,25^.

To apply PCP-MAE to flow cytometry data, we adapted the open-source implementation with two major modifications (**Figure 1**). First, we extended the model from 3D point clouds to four-dimensional cytometric feature space. This required modifying the CUDA implementation of Chamfer distance to compute reconstruction loss for 4D masked-patch predictions. Second, we incorporated sample-level hematologic supervision during pretraining by adding learnable classification (CLS) tokens for CBC and CPD markers, similar to the supervised learning efforts of Tozzo et al.^5^. This required two additional changes: modifying the attention mechanism to include CLS-token updates and extending the loss function to include supervised marker prediction (detailed below). In the original PCP-MAE architecture, visible tokens attend only to visible tokens, whereas masked tokens attend to both visible and masked tokens, preserving an asymmetric attention structure that supports masked-center prediction without leaking masked information into the visible-token encoder. We extended this mechanism with a CLS-token stream, in which CLS tokens were randomly initialized and introduced into the transformer encoder alongside visible and masked patch tokens. The CLS tokens attended to both visible and masked patch-token context while preserving the original PCP-MAE attention pattern. The resulting CLS embeddings were passed to task-specific prediction heads, each estimating a sample-level hematologic marker and contributing an auxiliary supervised marker-prediction loss.

**Figure 1.**
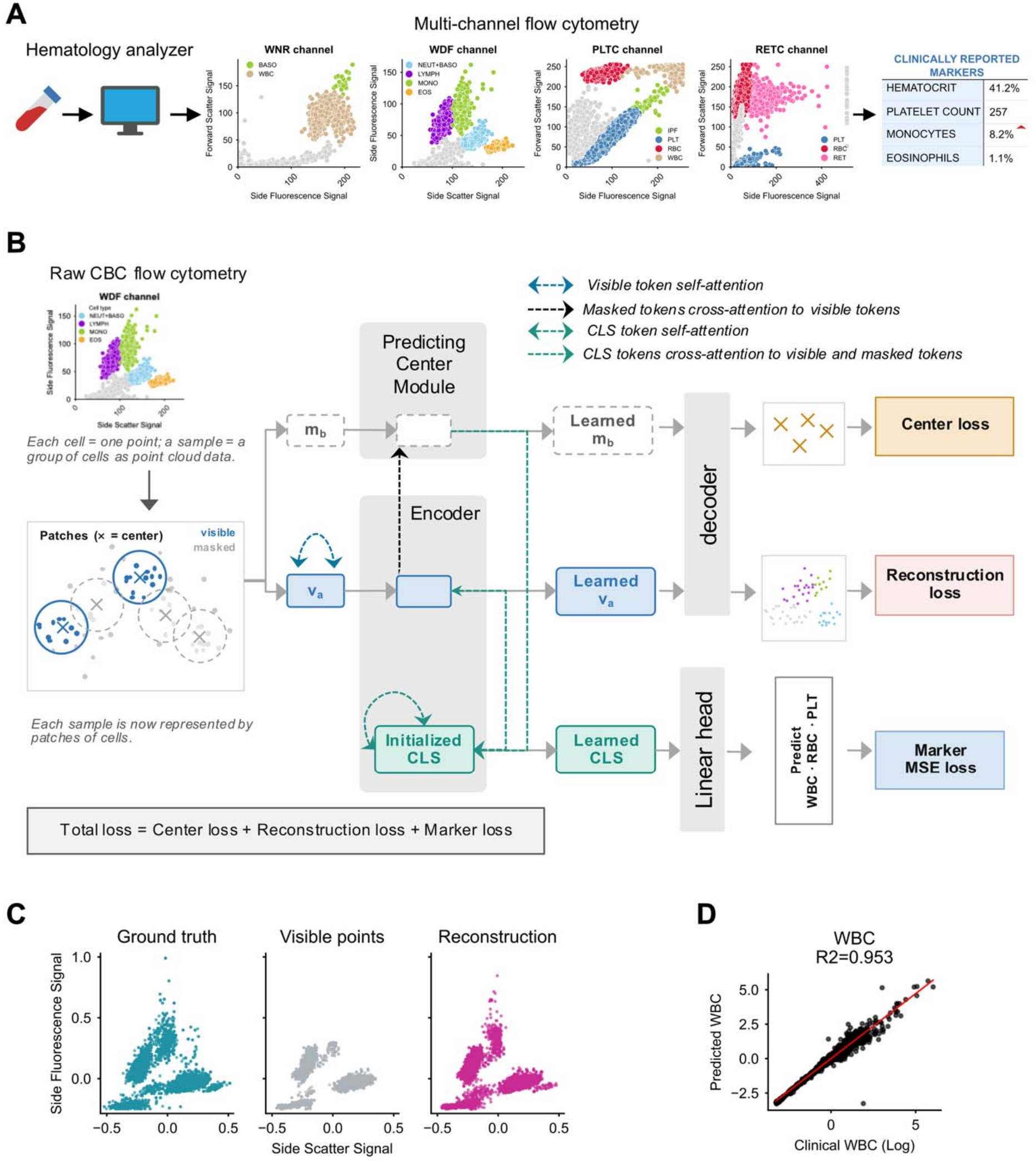
Foundation model schematic. **A.** Example of raw multi-channel flow cytometry data **B.** Schematic illustration of the training and model architecture, including the three loss types (center, reconstruction, and marker). The model is jointly trained on data reconstruction, via the center and reconstruction loss, as well as predicting sample-associated marker values, via marker loss and the use of CLS tokens. **C.** Illustration of reconstruction of a partially masked WDF channel sample, including for fully masked cell types. **D.** Marker prediction error (marker loss) for predicting white blood cell count using CLS tokens. Foundation model architecture. C. Illustration of model inputs and reconstruction outputs. D. Correlation of wbc CLS marker input and prediction.

### Selection of CBC and CPD markers as CLS tokens

The hematologic markers used for CLS training included CBC markers (wbc, plt, rbc, etc.), white cell differential markers (absolute lymphocyte count, neutrophil count, monocyte count, etc.), and the non-reported CPD markers. Markers reflecting cell percentages (e.g., lymphocyte percentage) were excluded, while corresponding absolute cell counts were retained. Among markers reflecting variations of the same information (e.g., rdw-sd as standard deviation versus rdw-cv as coefficient of variation), only the marker with least missingness was included. Finally, markers with high missingness (>90%) were excluded. This led to a set of 41 target markers to use for CLS training. The distribution of each marker across the training set was visually inspected, and log-transformation was applied to all skewed markers (**Supplementary Table 1**). During training, each marker was Z-score normalized based on training set properties.

Since each channel encodes information for different cell types, (e.g., WNR reports markers for total white cell counts whereas WDF reports differential markers), each of the 41 markers was manually classified as either being directly derivable from the single-cell channel or not (e.g., lymphocyte count is derived from the WDF channel, but hemoglobin is not; see **Supplementary Table 1** for a full list). We trained models using different ratios of weights between derived and external markers, which is reflected in the model loss function (detailed below).

### Loss function

The model was trained with a joint objective consisting of three components: masked reconstruction loss, center-position loss, and CLS-token loss. Reconstruction loss and center prediction loss were computed for each masked region, as defined by the original PCP-MAE formulation, which was extended to include a weighted CLS loss in our study:

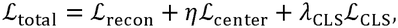

where ℒ_recon_ is the reconstruction loss, ℒ_center_ is the center-position prediction loss, and *λ*_CLS_ controls the relative weighting between the CLS-token loss ℒ_CLS_ and patch loss (ℒ_recon_, ℒ_center_). We used the default values in PCP-MAE codebase with L2 Chamfer-distance loss for ℒ_recon_, mean squared error (MSE) loss for ℒ_center_, and *η* = 0.1. *λ*_CLS_ was varied as a hyperparameter.

The CLS-token loss (ℒ_CLS_) was calculated as the normalized weighted mean of the derived and external marker losses:

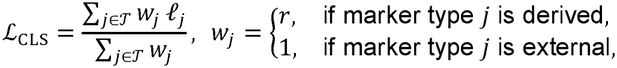

Here, T denoted the set of CLS markers, l*_j_* represented MSE loss of the marker *j*, and *w_j_* controlled the relative contribution between derived and external CLS tokens. Specifically, *w_j_* = *r* if *j* was a derived marker and *w_j_* = 1 if *j* was an external marker. To handle marker missingness across different samples, we used a label-masking approach for CLS loss calculation^26^.

### Data preparation

Prior to model training and inference, the following data preparation was applied for the flow cytometry samples. First, all samples were resampled to have the same number of cells. Sampling was without replacement if the cell count was higher than the required cell count, or with replacement if lower. Each sample was then divided into multiple patches with each patch represented by a group of cells and their values center-normalized (see **Figure 1B**). Unlike standard PCP-MAE implementations, rotation, translation and scale augmentations were not applied to the dataset, as these would distort the biologic meaning of the absolute values of each cell marker.

### Foundation model hyperparameters

We tuned three key hyperparameters throughout model training: the CLS loss weighting (*λ*_CLS_), derived-to-external CLS marker loss ratio (*r*), and the number of cells per sample. We evaluated three input sizes: 1,024, 4,096, and 12,288 cells per sample with their respective patch configurations: 32 points per patch with 64 patches, 64 points per patch with 128 patches, and 96 points per patch with 256 patches. Using 4,096 cells per sample, we tested five values for *λ*_CLS_: 10, 1, 1.0 × 10^−2^, 1.0 × 10^−4^, and 1.0 × 10^−7^ and three CLS marker loss ratios (derived/external; *r*): 0.1, 1, and 10. We also trained a model without CLS tokens to assess the contribution of the CLS objective function component. After identifying the best combinations of *λ*_CLS_ and *r*, we used that configuration to train models with 1,024 and 12,288 cells per sample and compared performance across input sizes. We also investigated the effect of the training set size on model performance. The full list of trained model configurations is shown in **Supplementary Table 2.** We used a learning rate warm-up schedule, starting the rate at 1.0 × 10^−6^, peaking at 5.0 × 10^−4^, and finally reaching the minimum at 5.0 × 10^−5^ until the last epoch. We also fixed these hyperparameters and used the default value in the original PCP-MAE: mask ratio as 0.6 and hidden dimensions as 384. Each model was trained for 1000 epochs.

### Downstream analysis model configuration and training

Foundation models were assessed over multiple downstream tasks: prediction of future hematologic markers, prediction of concurrently ordered non-CBC markers, and prediction of future patient outcomes. Downstream task training was performed using the three embedding types the model generated: visible patch embeddings, masked patch embeddings, and CLS embeddings. Visible patch embeddings represented learned activations from unmasked regions together with their positional information. Masked patch embeddings represented the learned features used to reconstruct the centers of masked regions. CLS embeddings provided sample-level summaries, with each CLS token trained to encode information related to a specific hematologic marker. Because visible and masked patch embeddings form unordered sets of local cell-population representations, downstream models using these embeddings were designed to preserve permutation invariance, similar to the foundation model itself. For model choice on these downstream tasks, we used two permutation-invariant supervised learning architectures: Deep CNN^27^ and Set Transformer++^28^. The Deep CNN-like model applied cell-level filters to summarize each cell across features and then used pooling layers to aggregate information from all cells into a sample-level representation. Set Transformer++ first projected each input element into a higher-dimensional space and used self-attention to model interactions among elements before generating sample-level predictions. To provide a comparison for the foundation model, both the Deep CNN and Set Transformer++ models were also trained using only the raw single-cell data inputs. In addition, for each outcome, we also trained a baseline linear (for continuous outcomes) or logistic (for binary outcomes) regression model using 4 CBC markers: wbc, plt, rbc, and rdw.

For hyperparameter tuning, we evaluated learning rates of 10^−5^ and 10^−6^ and batch sizes of 16 and 32. For Set Transformer++, we additionally tested 1, 2, and 3 encoder layers. For Deep CNN, we used two layers, following the original Deep CNN architecture. Each downstream model was trained to 500 epochs, and the best model was selected by validation set MSE for continuous outcomes, and area under the receiver operating characteristic curve (AUROC) for binary outcomes. For all models, performance was reported in the test set. Downstream tasks were trained using 80% of the downstream data set, with 10% of samples for validation and 10% of samples held out for testing.

### Downstream outcomes

We evaluated the model over three types of tasks: predicting future hematologic marker values, predicting concurrently ordered non-CBC markers, and predicting future patient outcomes (**Supplementary Figure 1**). Predicting subsequent hematologic markers in inpatient samples provided a clinically relevant test of whether single-cell embeddings capture early physiological shifts not reflected in coarse CBC-derived cell counts; while predicting concurrent marker values assessed the ability to infer broader physiologic traits from the single-cell data.

For predicting future markers, we considered CBC markers and white cell differential markers. For predicting concurrent markers we considered a wide array of commonly collected laboratory tests, encompassing: hemolysis markers (total bilirubin, lactate dehydrogenase), inflammatory markers (C-reactive protein [CRP], erythrocyte sedimentation rate [ESR]), metabolic markers (glucose, creatinine), iron status markers (ferritin), liver function markers (albumin, aspartate aminotransferase, alanine aminotransferase), and the reticulocyte count. For prognostic outcomes, we evaluated general clinical outcomes including emergency room (ER)-to-inpatient (IP) admission within 48 hours after ER presentation, and inpatient mortality, defined as death during or within 30 days after the IP encounter. We also evaluated future diagnosis of cancer, iron-deficiency anemia, and major acute cardiovascular events within 1yr of the CBC test. All diagnosis outcomes were defined based on ICD9 and ICD10 disease classification codes (disease code definitions are provided in **Supplementary Table 3**). Finally, we evaluated shorter-term outcomes of blood and urine culture positivity using flow samples collected from 48 hours before to 24 hours after culture collection. Flow files collected after a culture had already resulted as positive were excluded. For patients with multiple flow files near culture collection, the file closest to time of culture collection was used.

For ER to IP admissions, we excluded samples admitted to ER within 48 hours of data collection (2026 November 23); for IP mortality, we excluded samples admitted to IP within 30 days of data collection (2026 November 23). For disease occurrence, for each patient we kept their first outpatient flow test within the downstream test period as the index flow test. Disease occurrence was defined by the first qualifying disease diagnosis code. A positive 365-day outcome was assigned if that first qualifying diagnosis occurred within 365 days after the index flow test. Patients were excluded if they had a qualifying diagnosis before or within 7 days after the index sample. We also excluded samples collected within 365 days of the data extraction date (November 26, 2026) because these samples lacked sufficient follow-up time for outcome ascertainment. Among patients without the outcome, we excluded those whose last recorded encounter occurred within 365 days after the index flow test, to ensure complete 365-day follow-up.

### Statistical analysis

Statistical significance was defined as a two-sided P value < 0.05 unless otherwise specified. Continuous outcomes were compared using Student’s t test, and event rates were compared using the chi-squared test. Model selection was based on performance in the validation dataset, and final performance was reported in the test dataset. For continuous outcomes, performance was assessed using MSE. For categorical outcomes, performance was assessed using AUROC and area under the precision-recall curve (AUPRC). Models were implemented in Python 3.10 using PyTorch 2.0.1 with PyTorch-CUDA 11.8.

## Results

### Study population

The foundation model was trained separately for WNR (n=542,115 samples), and WDF (n=322,360 samples) channels, with channels-specific cohort characteristics given in **Table 1**. The mean age in WNR was 53.40 (SD 18.72) yr and in WDF was 52.71yr (SD 18.84), with 48.33% and 48.02% as male respectively.

**Table 1.**
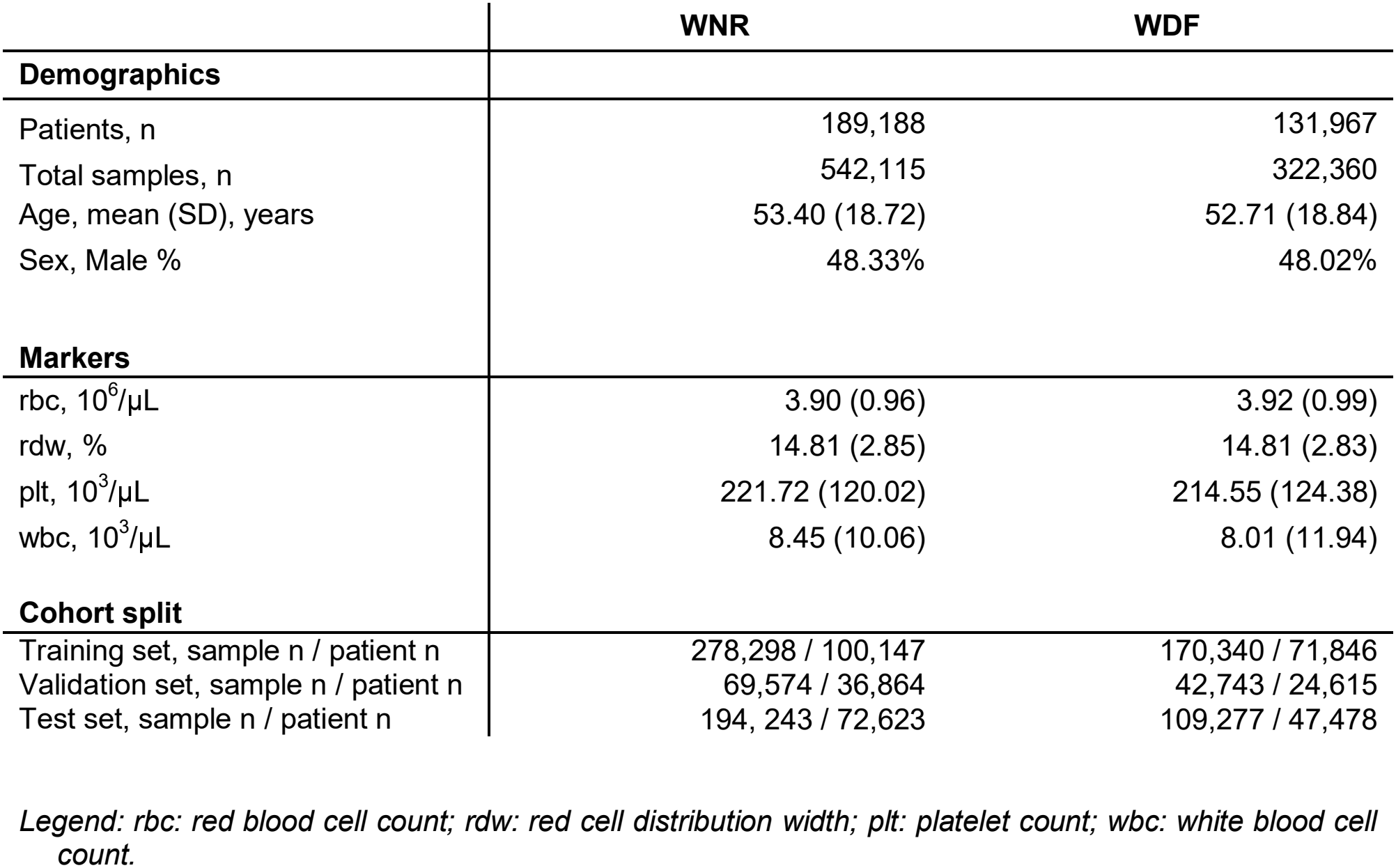
Baseline characteristics.

### Foundation models successfully generated rich hematologic embeddings

Under large-scale self-supervised learning, the foundation model successfully trained, achieving sustained validation set loss reductions over hundreds of epochs (**Figure 2A**). To evaluate effects of model hyperparameters on performance, we chose to evaluate the performance of foundational model embeddings for prediction of a patient’s next measured white cell count – given this is general clinical signal of future hematologic state – taking mean squared error as the primary performance metric. For this task, we used the Set Transformer++ model for downstream prediction, as under testing it consistently outperformed the Deep CNN model (**Figure 2B**). Across the hyperparameter configurations tested for the downstream models, validation loss was comparable between encoder depths, learning rates, and batch sizes (**Supplementary Table 4**), so we retained the configuration of a learning rate of 1.0 × 10^−6^, a batch size of 16, and a single encoder layer to limit overfitting of the downstream model to the embedding space. Based on wbc prediction performance at epoch 400, incorporation of both CLS and reconstruction embeddings produced the best outcomes (**Supplementary Figure 2**), with a 24.5% MSE reduction compared to a model trained without CLS tokens. Given this, we examined the optimal relative weighting between reconstruction and CLS loss, finding that a weighting of 1.0 × 10^−4^ for *λ*_CLS_ produced the best performance (**Figure 2C**). Surprisingly, we found that the relative weighting of different CLS markers did not significantly affect model performance (**Figure 2D**). Based on these results, all further results in the study were generated with joint reconstruction and CLS loss training with *λ*_CLS_=1.0 × 10^−4^, and *r* =1.

**Figure 2.**
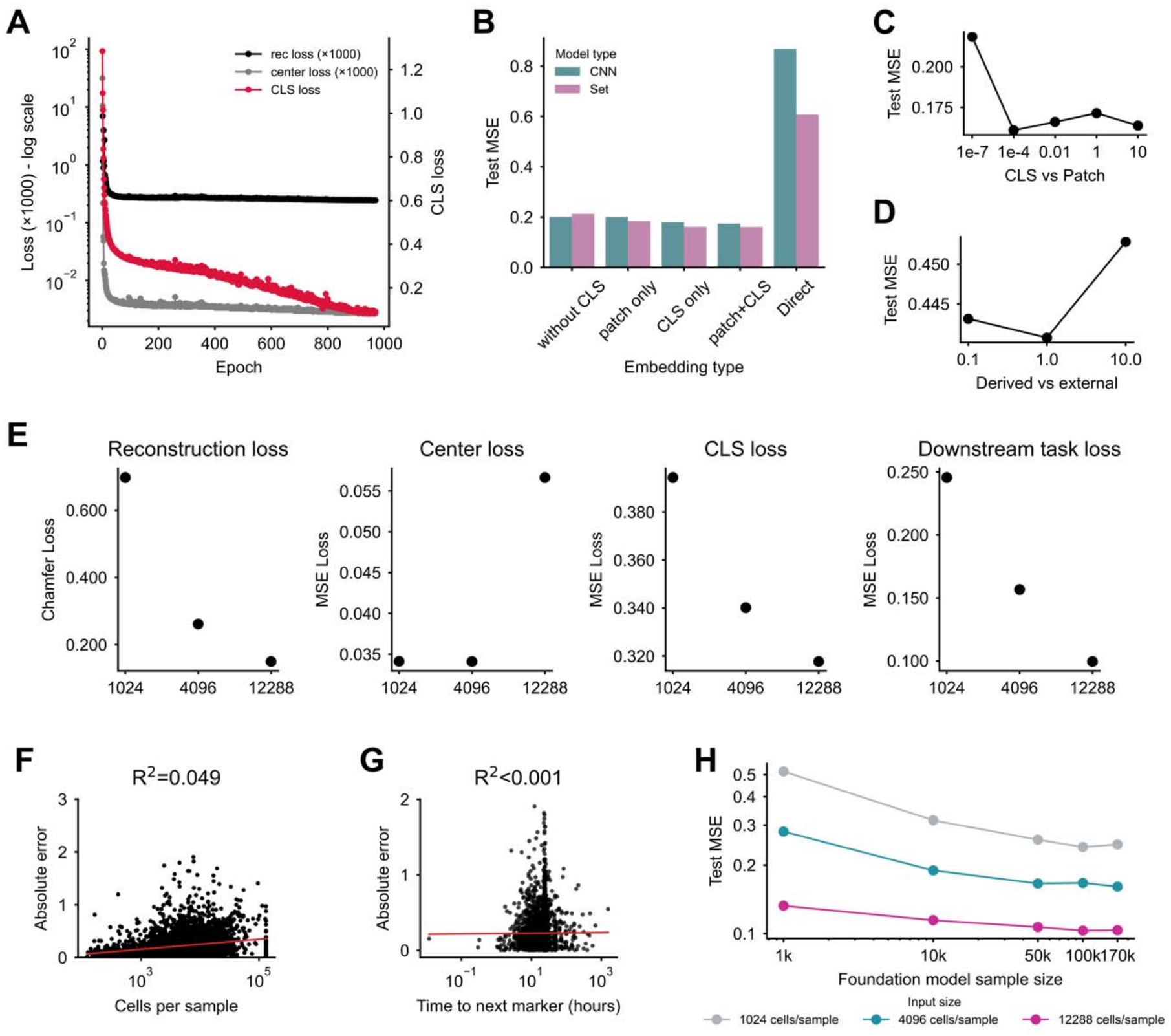
Foundation model performance across model configurations and downstream hematologic markers. A. Foundation model loss from WDF, 4096 cells per sample. B. Test MSE on predicting the next wbc at epoch 400, by different embedding type: patch embeddings from a model trained without CLS, patch only, CLS only, patch and CLS; the latter three were from foundation models trained with CLS. C. Comparing weights of CLS loss to point cloud center and reconstruction loss, evaluated by downstream task of predicting next wbc using inpatient WDF samples. D. Comparing weights of CLS derived vs external markers, evaluated by the mean MSE loss of downstream task of predicting next wbc, rbc, plt, and rdw, using inpatient WDF samples. E. Comparing model performance according to the sampled cell counts for foundation model training, evaluated by foundation model loss and downstream task of predicting next wbc using inpatient WDF samples. F. Correlation of the original number of cells in each sample and the absolute prediction error of inpatient next wbc values using WDF samples; R^2^ is computed between absolute errors and log10 of cell count. G. Correlation of the time between current and next wbc results and the absolute prediction error of predicting next wbc values using inpatient WDF samples; R^2^ is computed between absolute errors and log10 of time to next marker. H. Effect of training sample size in foundation model training, evaluated by downstream task of predicting next wbc using inpatient WDF samples.

Using these settings, we estimated the effect of the number of input cells per sample on model performance (**Figure 2E**). We found that models trained with larger input sizes produced lower reconstruction and CLS loss, but higher center loss. However, this translated into significant improvements for predicting future wbc values (MSE 0.247 v 0.104, for input sizes of 1024 v 12,288; p < 0.001) (**Figure 2E**). Similar results were not seen when performing direct prediction with the single-cell data, with MSE of 0.608 and 0.617 respectively, for input cell sizes of 4,096 and 12,288. This suggests that the embedding model in particular may learn more complex representations, which benefit from the increased cell inputs in ways that direct prediction does not.

Next, we examined model performance across sample-level conditions that could affect representation quality. Because each CBC test was resampled to a fixed input size during preprocessing, tests with fewer original cells required sampling with replacement, whereas tests with more cells were subsampled without replacement. We therefore tested whether prediction error varied with the original number of available cells. For the foundation model, prediction error did not correlate with the original cell count per sample (R^2^=0.049), suggesting that downstream performance was not systematically affected by variation in cell yield before resampling (**Figure 2F**). Performance was also stable across the time interval to the next blood draw when predicting next wbc (R^2^<0.01; **Figure 2G**), suggesting the model learned general representations of a patient’s hematologic state.

### The foundation model showed only limited scaling law response

We measured MSE for predicting future wbc values under variations in both cell input size, and total training sample size (**Figure 2H**). MSE generally declined with increasing training sample size, with the largest gains observed when fewer cells were available per sample. By contrast, models trained with more cells per sample achieved lower overall error and showed a more gradual improvement with additional samples. For all training sample sizes, only minimal improvements were seen when moving from 50,000 samples to 170,000 samples, suggesting limited benefit from increasing data sizes. This aligns with other results in the literature, which have highlighted that machine learning model scaling laws may not hold as strongly in biological datasets^29^.

### The foundation model consistently outperforms direct prediction, across varied tasks

The foundation model produced generally more accurate predictions than a baseline model (linear/logistic regression with 4 CBC markers), or supervised learning of the single-cell data (using Set Transformer++), across three sets of tasks: predicting future CBC markers; predicting concurrent non-CBC markers; and predicting patient outcomes (**Figure 3**). For predicting future markers, the foundation model produced low MSE for white cell related features, with more moderate MSE for red cell and platelet features (**Figure 3A**, **Table 2**); likely due to the WNR and WDF channels predominantly containing white cell measurements. Even for these non-white cell features, when fused with the baseline features (plt, rbc, rdw, wbc) the foundation model typically generated performance improvements over the baseline model alone (**Table 2**). Larger improvements were seen for prediction of future white cell differential markers, with the foundation model drastically outperforming both the baseline and direct prediction models. This was true even when only using the WNR channel, which does not directly contain white cell differential information. This suggests that the foundation model may allow for extraction of meaningful white cell sub-population features, even in cases where white cell differential profiling was not clinically performed.

**Figure 3.**
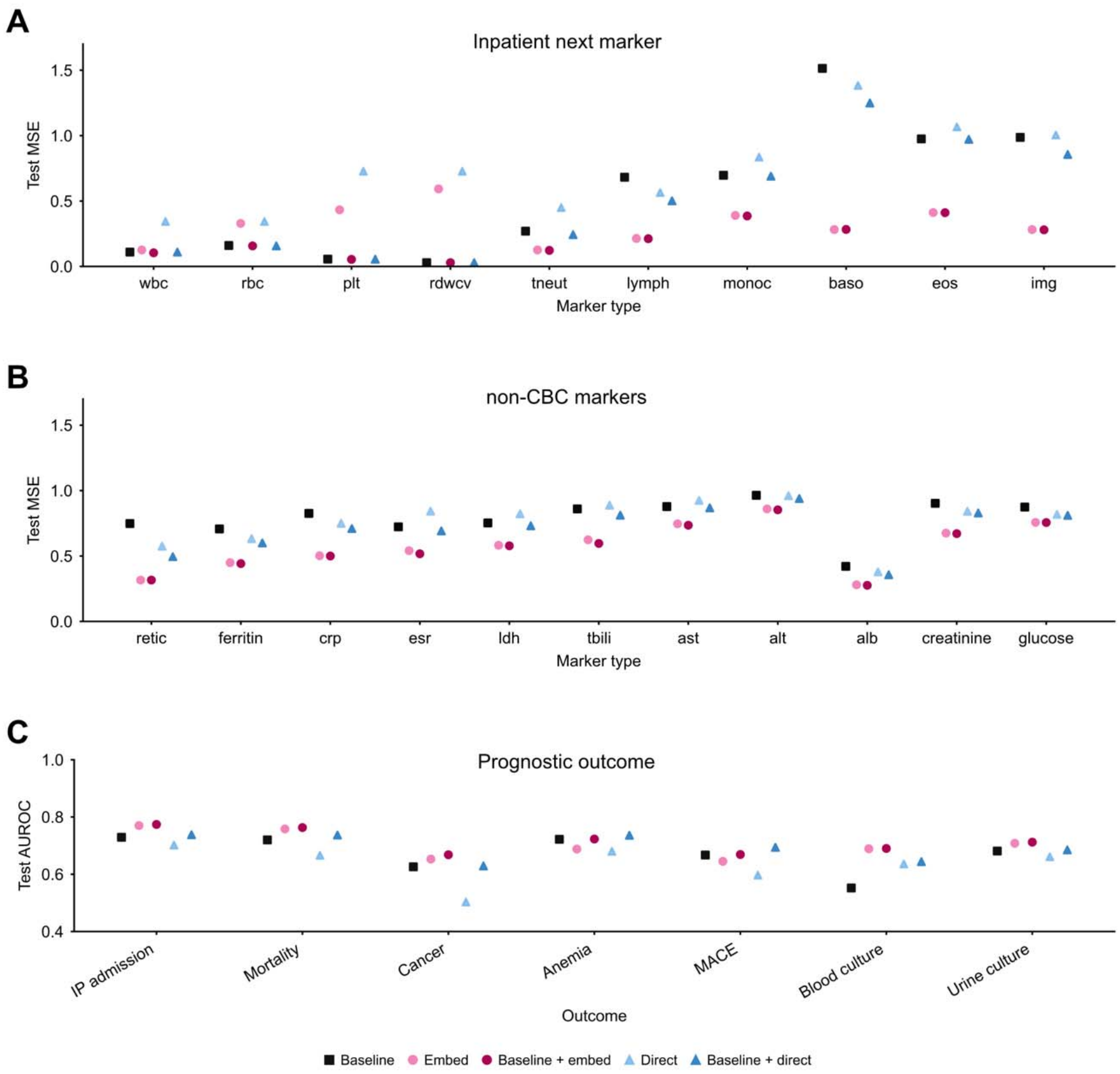
Downstream performance comparing baseline models of 4 CBC markers, embeddings trained with Set Transformer++, direct prediction using raw flow cytometry data trained with Set Transformer++, and the combination of baseline with embeddings prediction and baseline with direct prediction. A. Performance on predicting the next marker value. B. Performance on predicting concurrently ordered deep hematologic markers and non-hematologic markers. C. Performance on predicting disease occurrence. Sample sizes of each prediction outcome are provided in **Supplementary Table 5**. wbc:white cell count; rbc: red cell count; plt: platelet count; rdw: red cell distribution width; tneut: absolute neutrophil count; lymph: absolute lymphocyte count; monoc: absolute monocyte count; baso: absolute basophil count; eos: absolute eosinophil count; img: immature granulocyte count; retic: reticulocyte count; fer: ferritin; crp: C-reactive protein; esr: erythrocyte sedimentation rate; ldh: lactate dehydrogenase; tbili: total bilirubin; ast: aspartate aminotransferase; alt: alanine aminotransferase; alb: albumin; cre: creatinine; glu: glucose. MACE: major adverse cardiovascular events.

**Table 2.**
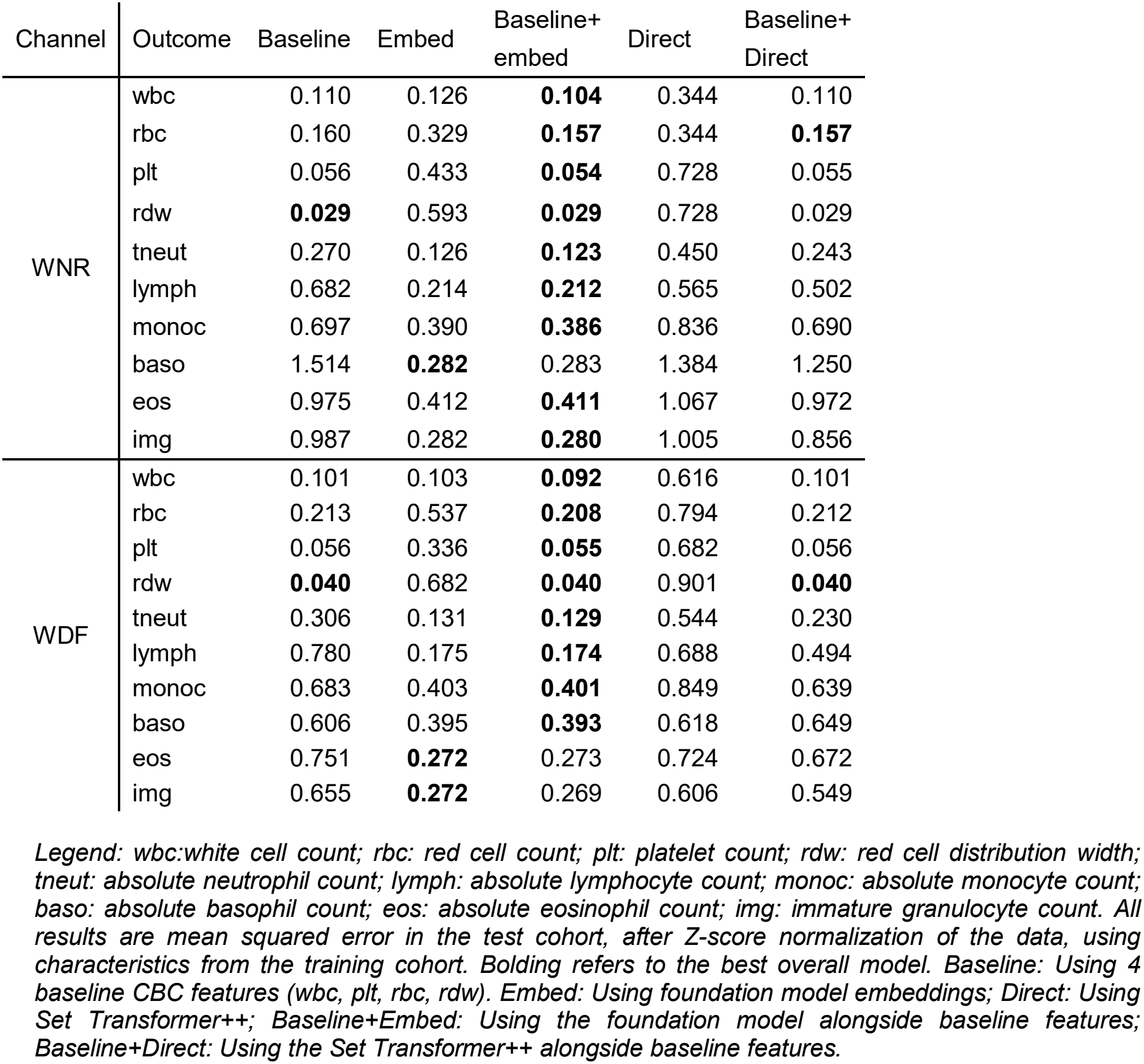
Performance for prediction of future marker values (mean squared error)

| Channel | Outcome | Baseline | Embed | Baseline+ embed | Direct | Baseline+ Direct |
|---|---|---|---|---|---|---|
| WNR | wbc | 0.110 | 0.126 | **0.104** | 0.344 | 0.110 |
|  | rbc | 0.160 | 0.329 | **0.157** | 0.344 | **0.157** |
|  | plt | 0.056 | 0.433 | **0.054** | 0.728 | 0.055 |
|  | rdw | **0.029** | 0.593 | **0.029** | 0.728 | 0.029 |
|  | tneut | 0.270 | 0.126 | **0.123** | 0.450 | 0.243 |
|  | lymph | 0.682 | 0.214 | **0.212** | 0.565 | 0.502 |
|  | monoc | 0.697 | 0.390 | **0.386** | 0.836 | 0.690 |
|  | baso | 1.514 | **0.282** | 0.283 | 1.384 | 1.250 |
|  | eos | 0.975 | 0.412 | **0.411** | 1.067 | 0.972 |
|  | img | 0.987 | 0.282 | **0.280** | 1.005 | 0.856 |
| WDF | wbc | 0.101 | 0.103 | **0.092** | 0.616 | 0.101 |
|  | rbc | 0.213 | 0.537 | **0.208** | 0.794 | 0.212 |
|  | plt | 0.056 | 0.336 | **0.055** | 0.682 | 0.056 |
|  | rdw | **0.040** | 0.682 | **0.040** | 0.901 | **0.040** |
|  | tneut | 0.306 | 0.131 | **0.129** | 0.544 | 0.230 |
|  | lymph | 0.780 | 0.175 | **0.174** | 0.688 | 0.494 |
|  | monoc | 0.683 | 0.403 | **0.401** | 0.849 | 0.639 |
|  | baso | 0.606 | 0.395 | **0.393** | 0.618 | 0.649 |
|  | eos | 0.751 | **0.272** | 0.273 | 0.724 | 0.672 |
|  | img | 0.655 | **0.272** | 0.269 | 0.606 | 0.549 |

*Legend: wbc:white cell count; rbc: red cell count; plt: platelet count; rdw: red cell distribution width; tneut: absolute neutrophil count; lymph: absolute lymphocyte count; monoc: absolute monocyte count; baso: absolute basophil count; eos: absolute eosinophil count; img: immature granulocyte count. All results are mean squared error in the test cohort, after Z-score normalization of the data, using characteristics from the training cohort. Bolding refers to the best overall model. Baseline: Using 4 baseline CBC features (wbc, plt, rbc, rdw). Embed: Using foundation model embeddings; Direct: Using Set Transformer++; Baseline+Embed: Using the foundation model alongside baseline features; Baseline+Direct: Using the Set Transformer++ alongside baseline features.*

Significant performance improvements over direct and baseline models were also seen when predicting concurrently ordered non-CBC markers (**Figure 3B**, **Table 3**). Across an array of inflammatory, metabolic, liver, and renal markers, the embedding consistently achieved far lower error than either the baseline or Set Transformer++ model. For prediction of erythroid markers (reticulocyte count, erythrocyte sedimentation rate), better performance was achieved with the WNR channel than the WDF channel, suggesting the foundation model may partially infer red cell characteristics from the nucleated cell population. Conversely, for inflammatory markers (CRP, lactate dehydrogenase), the WDF channel showed stronger performance, suggesting these signals may be more extractable from the differentiated white cell populations.

**Table 3.**
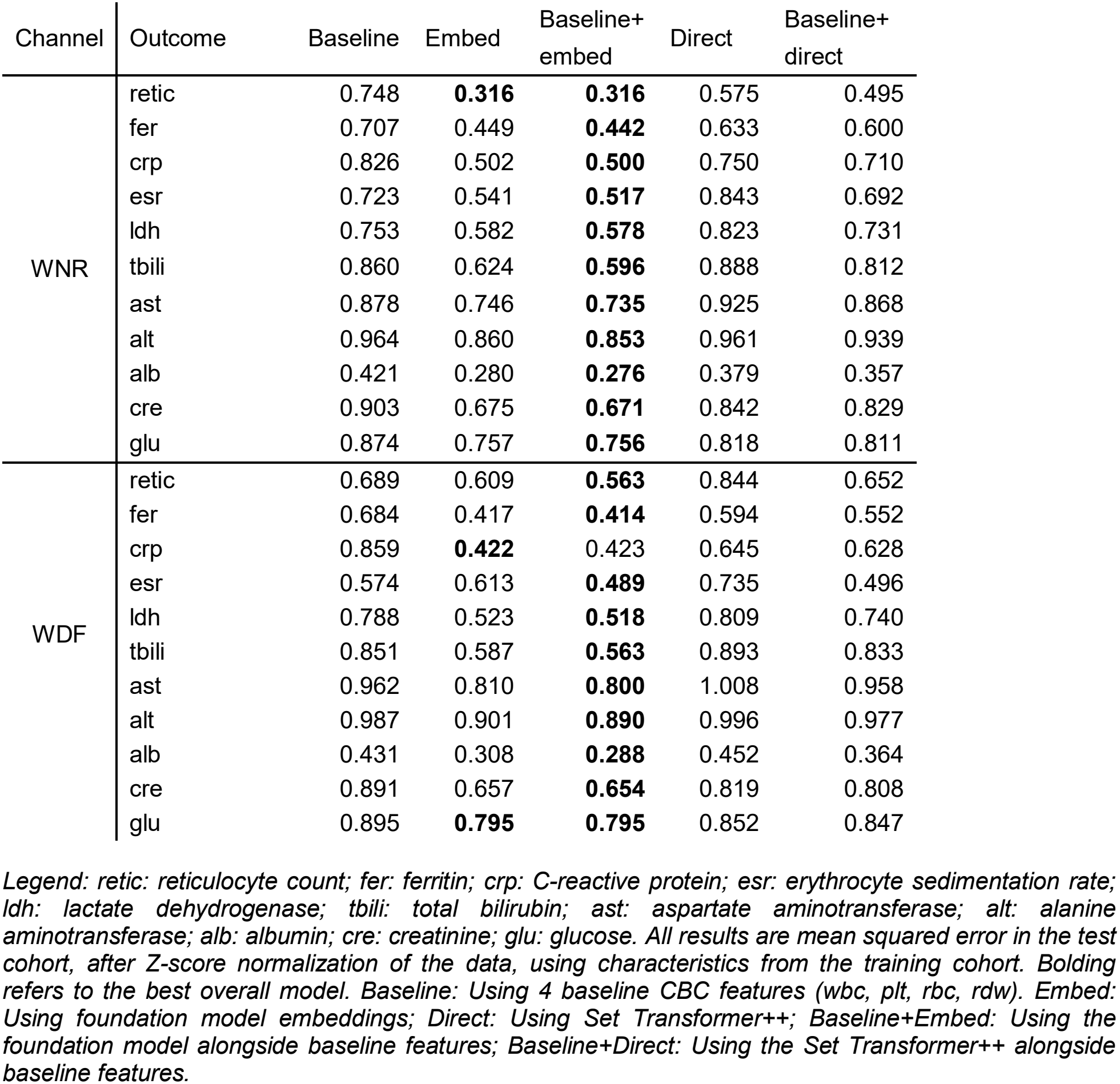
Performance for prediction of concurrent non-CBD markers (mean squared error)

| Channel | Outcome | Baseline | Embed | Baseline+ embed | Direct | Baseline+ direct |
|---|---|---|---|---|---|---|
| WNR | retic | 0.748 | **0.316** | **0.316** | 0.575 | 0.495 |
|  | fer | 0.707 | 0.449 | **0.442** | 0.633 | 0.600 |
|  | crp | 0.826 | 0.502 | **0.500** | 0.750 | 0.710 |
|  | esr | 0.723 | 0.541 | **0.517** | 0.843 | 0.692 |
|  | ldh | 0.753 | 0.582 | **0.578** | 0.823 | 0.731 |
|  | tbili | 0.860 | 0.624 | **0.596** | 0.888 | 0.812 |
|  | ast | 0.878 | 0.746 | **0.735** | 0.925 | 0.868 |
|  | alt | 0.964 | 0.860 | **0.853** | 0.961 | 0.939 |
|  | alb | 0.421 | 0.280 | **0.276** | 0.379 | 0.357 |
|  | cre | 0.903 | 0.675 | **0.671** | 0.842 | 0.829 |
|  | glu | 0.874 | 0.757 | **0.756** | 0.818 | 0.811 |
| WDF | retic | 0.689 | 0.609 | **0.563** | 0.844 | 0.652 |
|  | fer | 0.684 | 0.417 | **0.414** | 0.594 | 0.552 |
|  | crp | 0.859 | **0.422** | 0.423 | 0.645 | 0.628 |
|  | esr | 0.574 | 0.613 | **0.489** | 0.735 | 0.496 |
|  | ldh | 0.788 | 0.523 | **0.518** | 0.809 | 0.740 |
|  | tbili | 0.851 | 0.587 | **0.563** | 0.893 | 0.833 |
|  | ast | 0.962 | 0.810 | **0.800** | 1.008 | 0.958 |
|  | alt | 0.987 | 0.901 | **0.890** | 0.996 | 0.977 |
|  | alb | 0.431 | 0.308 | **0.288** | 0.452 | 0.364 |
|  | cre | 0.891 | 0.657 | **0.654** | 0.819 | 0.808 |
|  | glu | 0.895 | **0.795** | **0.795** | 0.852 | 0.847 |

*Legend: retic: reticulocyte count; fer: ferritin; crp: C-reactive protein; esr: erythrocyte sedimentation rate; ldh: lactate dehydrogenase; tbili: total bilirubin; ast: aspartate aminotransferase; alt: alanine aminotransferase; alb: albumin; cre: creatinine; glu: glucose. All results are mean squared error in the test cohort, after Z-score normalization of the data, using characteristics from the training cohort. Bolding refers to the best overall model. Baseline: Using 4 baseline CBC features (wbc, plt, rbc, rdw). Embed: Using foundation model embeddings; Direct: Using Set Transformer++; Baseline+Embed: Using the foundation model alongside baseline features; Baseline+Direct: Using the Set Transformer++ alongside baseline features.*

The foundation model also showed the strongest performance for prediction of general patient outcomes (mortality, inpatient admission), and for predicting urine or blood culture positivity (**Figure 3C**, **Table 4**). However, performance was more mixed for prediction of future diagnoses, with the model having lower performance than the baseline model for anemia and major acute cardiovascular events. This suggests that the foundation model may be best suited to clinical prediction tasks with short timescales (given the short circulating lifespan of most white cells^30^) and tasks that have strong connection to hematologic or immunologic pathophysiology.

**Table 4.**
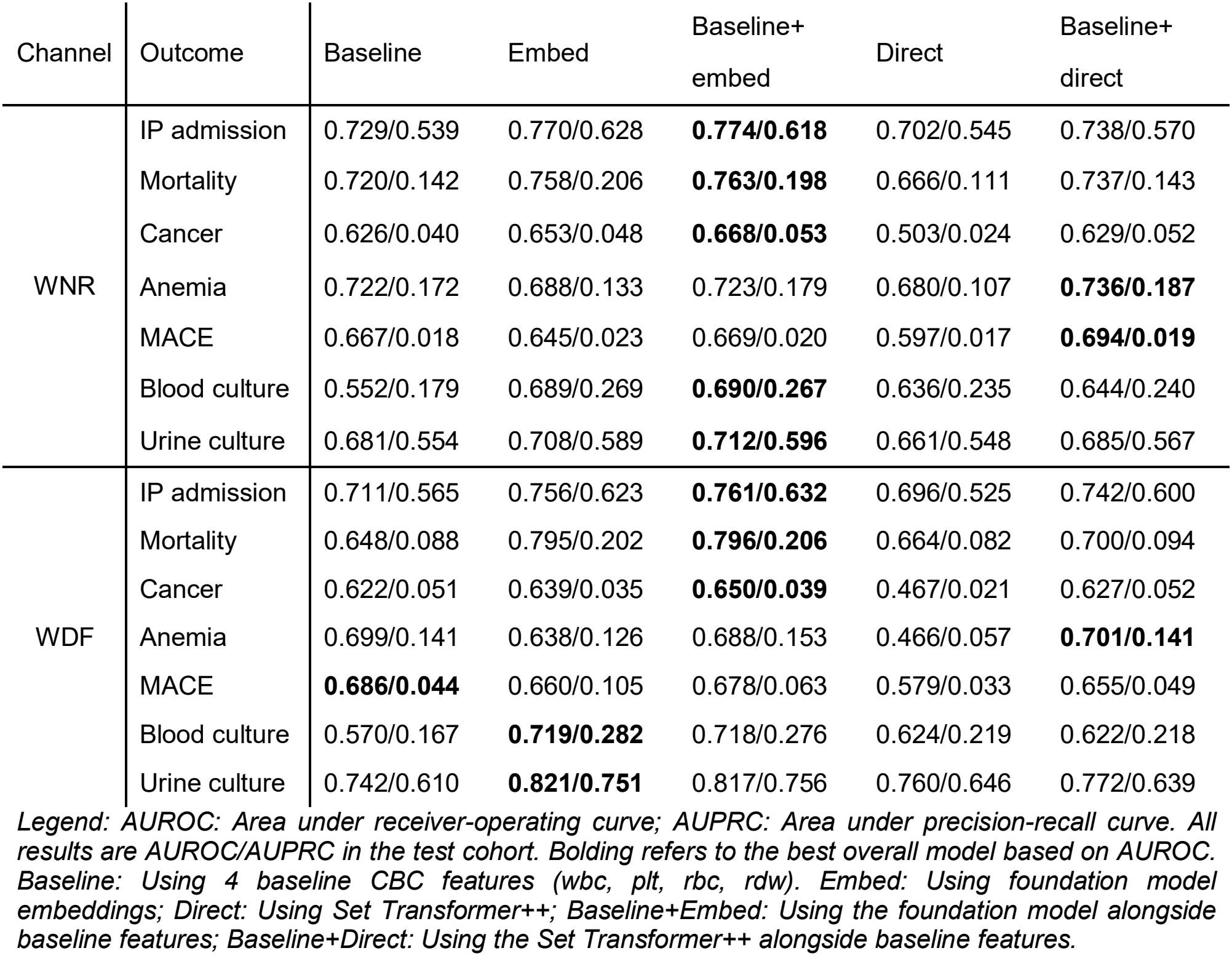
Predictive performance for patient outcomes (AUROC/AUPRC)

## Discussion

In this study, we developed a novel foundation model architecture, which created embeddings of hematologic state by balancing the capture of cell-cell interaction against macro-level sample features. The foundation model achieved stronger performance for various downstream tasks compared to direct supervised prediction from single-cell data and to a baseline model using 4 canonical CBC markers, with performance increasing as input cell counts increased, and with clear performance boosts from the incorporation of a CLS-token training objective.

Flow cytometry data can be naturally represented as an unordered set of cells, with each cell defined by its measured marker or scatter features. Prior studies have modeled such data using set-based architectures, including Set Transformers^28,31^ and topology-based analysis^32^ different from masked autoencoders such as PCP-MAE. By treating cellular features as point coordinates, point-cloud models can capture geometric relationships among cells, where proximity in cytometric feature space reflects similar scatter or marker profiles and may correspond to related cell populations. Our adaptation of PCP-MAE into this space highlights this similarity and suggests that other point-cloud based machine learning methods may also show value in flow cytometry applications.

However, comparative to point-cloud data, these hematologic samples also have an additional source of sample-level information: the CBC and CPD markers associated with the sample. Our approach harnessed this, by introducing a CLS prediction framework^33^ alongside the reconstruction framework of PCP-MAE. In natural language processing tasks, CLS tokens provide global sequence-level representations for downstream tasks (e.g., sentiment analysis, etc.)^33^. CLS tokens have also been used to generate cell-level summary representations for single cell RNA-seq data^34^. In our setting, CLS tokens learned sample-level embeddings that summarize CBC-derived single-cell distributions, complementing local geometric reconstruction losses with supervision from global hematologic phenotypes. Our results showed that the combination of CLS and reconstruction loss is important, with the best clinical performance achieved when both objectives were active. Some prior groups have leveraged these sample level markers for direct training on CBC single-cell data, such as in the work of Tozzo et al.^5^, which showed strong associations of detected single-cell data features with clinical outcomes; while other recent efforts have used foundation model development with antibody flow cytometry panels^11^. Our work builds on these efforts to show how joint reconstruction and marker prediction training can be used to generate effective and flexible hematologic embeddings of the CBC single-cell data, with utility across diverse clinical tasks.

Downstream analysis highlights that the foundation model generates a high-information embedding of the CBC data. Across the clinical tasks we investigated, the foundation model outperformed direct supervised approaches for the majority of tasks, with the biggest benefits seen for hematologic and white-cell related tasks. The foundation model also showed more significant improvements as cell sample size increased, compared to these supervised models. This suggests that foundation-model pretraining more effectively converted single-cell observations into a useful representational signal, supporting the broader value of foundation-models for hematologic data. Similar benefits of representation learning for clinical prediction have been reported by Krueter et al.^12^ and Zhang et al.^35^, who showed that CBC embeddings from a foundation model can successfully be used to predict iron-deficiency across multiple sites. Our work builds on these efforts, providing evidence that CBC embeddings can provide valuable information across diverse clinical tasks.

The ability of foundation models to forecast subsequent CBC values suggests that raw blood-cell distributions contain early phenotypic signals of hematologic state evolution before these changes are fully reflected in aggregate CBC markers. This may be particularly valuable in settings that require dynamic monitoring, including intensive care^36^, postoperative recovery^37^, chemotherapy follow-up^38^, and chronic hematologic disease management^20,39^. In these contexts, a foundation model that converts routinely acquired CBC-derived cellular data into reusable embeddings could support earlier detection of physiologic shifts and improve short-interval risk assessment.

These embeddings also captured broader physiologic signals, as reflected by their associations with both deeper hematologic markers and non-hematologic laboratory measures. WNR and WDF embeddings showed channel-specific behavior, with each channel contributing differently across marker types. For example, WNR embeddings performed well for reticulocyte- and red-cell-related indices, including ESR, whereas WDF embeddings were more informative for inflammatory signals such as CRP. These patterns suggest that CBC-derived single-cell embeddings preserve biologically meaningful, channel-specific information that reflects hematologic and inflammatory physiology beyond conventional CBC counts.

For prognostic outcomes, the larger performance gain for blood culture prediction suggests that single-cell embeddings may be most useful when the target outcome is closely linked to circulating blood-cell phenotypes and/or occurs over a shorter clinical time horizon (i.e., days not months). This appears sensible, given the WNR and WDF channels overwhelmingly are based on white cell measurements, meaning they will provide less relevant signal for non-hematologic tasks, or over long time horizons, given shorter circulating white cell lifespans^30^. Future work should therefore define where these embeddings add the greatest clinical value by considering the proximity of the outcome relative to circulating blood cells life cycle, the prediction horizon, and outcome prevalence. In addition, future work should focus on incorporating red cell or platelet population data (i.e., single-cell data, or impedance measurements) as has been used in Kreuter et al.’s iron deficiency work^12^, to enhance value for broader hematologic tasks.

## Conclusions

In conclusion, we developed a foundation-model framework that transforms routine CBC-derived single-cell flow cytometry data into deeper representations of a patient’s hematologic state. These hematologic embeddings provided rich data, that was more predictive of future hematologic states and patient outcomes than direct prediction using the same data source. These findings show that routinely generated CBC cytometry data can serve as a scalable source for general-purpose hematologic representations, supporting diverse downstream clinical tasks.

## Acknowledgments

We thank the UW Department of Laboratory Medicine and Pathology Informatics Team for their assistance with archiving single-cell data.

## Data availability

Due to restrictions on protected health information, individual patient data cannot be shared.

## Author contributions

YLC and BHF conceived of the study. Primary data collection and model training was performed by YLC, with contributions from AA and CZ. FL and JH contributed to data interpretation and provided clinical input. All authors contributed to manuscript writing and editing.

## Ethics

This study was performed under a protocol approved by the University of Washington Institutional Review Board, under a waiver of informed consent, due to minimal risk.

## References

1. Horton S, Fleming KA, Kuti M, et al. The Top 25 Laboratory Tests by Volume and Revenue in Five Different Countries. Am J Clin Pathol. 2019;151(5):446–451. doi:10.1093/ajcp/aqy165

2. Pozdnyakova O. Hematopathology Practice in the Digital Era: What has Changed? Int J Lab Hematol. 2026;48(3):503–511. doi:10.1111/ijlh.14515

3. Park SH, Park CJ, Lee BR, et al. Establishment of Age- and Gender-Specific Reference Ranges for 36 Routine and 57 Cell Population Data Items in a New Automated Blood Cell Analyzer, Sysmex XN-2000. Ann Lab Med. 2016;36(3):244–249. doi:10.3343/alm.2016.36.3.244

4. Chaudhury A, Miller GD, Eichner D, Higgins JM. Single-cell modeling of routine clinical blood tests reveals transient dynamics of human response to blood loss. eLife. 2019;8:e48590. doi:10.7554/eLife.48590

5. Tozzo V, Zhang LH, Ranganath R, Higgins JM. Transformer-based artificial intelligence on single-cell clinical data for homeostatic mechanism inference and rational biomarker discovery. medRxiv. Preprint posted online March 25, 2025:2025.03.24.25324556. doi:10.1101/2025.03.24.25324556

6. Chen YL, Zhang C, Lucas F, Hadlock J, Foy BH. Deep phenotyping of blood cell data reveals novel clinical biomarkers. Clin Chem Lab Med CCLM. Published online October 28, 2026. doi:10.1515/cclm-2026-0822

7. Muneer A, Zhang K, Hamdi I, et al. Foundation models in biomedical imaging: turning hype into reality. Nat Biomed Eng. 2026;10(8):1557–1575. doi:10.1038/s41551-026-01762-z

8. Liu H, Cai W, Sun Y, et al. Foundation models in omics research: a comprehensive survey. Brief Bioinform. 2026;27(4):bbag439. doi:10.1093/bib/bbag439

9. Li J, Aguirre AD, Junior VM, et al. An Electrocardiogram Foundation Model Built on over 10 Million Recordings. NEJM AI. 2025;2(7):AIoa2401033. doi:10.1056/AIoa2401033

10. Khan A, Forster DT, Harsh M, et al. Identifying cohorts at elevated risk of cancers using generative modeling of patient health states. medRxiv. Preprint posted online September 19, 2026:2026.09.09.26362676. doi:10.64898/2026.09.09.26362676

11. Grespan MM, Morrison MJ, O’Fallon B, et al. EventHorizon: A Foundation Model for Clinical Flow Cytometry. bioRxiv. Preprint posted online October 10, 2026:2026.06.18.733197. doi:10.64898/2026.06.18.733197

12. Kreuter D, Taylor J, Deltadahl S, et al. Artificial Intelligence for Pre-Anaemic Iron Deficiency Detection Using Rich Complete Blood Count Data. medRxiv. Preprint posted online June 20, 2025:2025.06.18.25329494. doi:10.1101/2025.06.18.25329494

13. Robinson JP. Flow cytometry: past and future. BioTechniques. 2022;72(4):159-169. doi:10.2144/btn-2022-0005

14. Lemkus L, Lawrie D, Vaughan J. The utility of extended differential parameters as a biomarker of bacteremia at a tertiary academic hospital in persons with and without HIV infection in South Africa. PloS One. 2022;17(2):e0262938. doi:10.1371/journal.pone.0262938

15. Buoro S, Seghezzi M, Vavassori M, et al. Clinical significance of cell population data (CPD) on Sysmex XN-9000 in septic patients with our without liver impairment. Ann Transl Med. 2016;4(21):418. doi:10.21037/atm.2016.10.73

16. van Krimpen SJ, Koenen HJPM, van Cranenbroek B, et al. Hemocytometric Parameters Associated with Bacterial and Viral Etiology in COPD Exacerbations: An Exploratory Analysis. COPD J Chronic Obstr Pulm Dis. 2026;23(1):2733469. doi:10.1080/15412555.2026.2733469

17. Syed-Abdul S, Firdani RP, Chung HJ, et al. Artificial Intelligence based Models for Screening of Hematologic Malignancies using Cell Population Data. Sci Rep. 2020;10(1):4583. doi:10.1038/s41598-020-61247-0

18. Furundarena JR, Araiz M, Uranga M, et al. The utility of the Sysmex XE-2100 analyzer’s NEUT-X and NEUT-Y parameters for detecting neutrophil dysplasia in myelodysplastic syndromes. Int J Lab Hematol. 2010;32(3):360–366. doi:10.1111/j.1751-553X.2009.01194.x

19. Ambayya A, Sahibon S, Yang TW, Zhang QY, Hassan R, Sathar J. A Novel Algorithm Using Cell Population Data (VCS Parameters) as a Screening Discriminant between Alpha and Beta Thalassemia Traits. Diagn Basel Switz. 2021;11(11):2163. doi:10.3390/diagnostics11112163

20. Pozdnyakova O, Niculescu RS, Kroll T, et al. Beyond the routine CBC: machine learning and statistical analyses identify research CBC parameter associations with myelodysplastic syndromes and specific underlying pathogenic variants. J Clin Pathol. 2023;76(9):624–631. doi:10.1136/jclinpath-2021-207860

21. Chen YL, Lucas F, Foy BH. Leveraging Hematologic Single-Cell Measurements for Patient Triage and Outcome Prediction. J Appl Lab Med. 2025;10(6):1600–1606. doi:10.1093/jalm/jfaf127

22. Thengane V, Zhu X, Bouzerdoum S, Phung SL, Li Y. Foundational Models for 3D Point Clouds: A Survey and Outlook. arXiv. Preprint posted online January 30, 2025:arXiv:2501.18594. doi:10.48550/arXiv.2501.18594

23. Yu X, Tang L, Rao Y, Huang T, Zhou J, Lu J. Point-BERT: Pre-training 3D Point Cloud Transformers with Masked Point Modeling. *arXiv*. Preprint posted online June 6, 2022:arXiv:2111.14819. doi:10.48550/arXiv.2111.14819

24. Pang Y, Wang W, Tay FEH, Liu W, Tian Y, Yuan L. Masked Autoencoders for Point Cloud Self-supervised Learning. arXiv. Preprint posted online March 28, 2022:arXiv:2203.06604. doi:10.48550/arXiv.2203.06604

25. Zhang X, Zhang S, Yan J. PCP-MAE: Learning to Predict Centers for Point Masked Autoencoders. *arXiv*. Preprint posted online October 24, 2024:arXiv:2408.08753. doi:10.48550/arXiv.2408.08753

26. Durand T, Mehrasa N, Mori G. Learning a Deep ConvNet for Multi-label Classification with Partial Labels. arXiv. Preprint posted online February 26, 2019:arXiv:1902.09720. doi:10.48550/arXiv.1902.09720

27. Hu Z, Tang A, Singh J, Bhattacharya S, Butte AJ. A robust and interpretable end-to-end deep learning model for cytometry data. Proc Natl Acad Sci U S A. 2020;117(35):21373–21380. doi:10.1073/pnas.2003026117

28. Zhang LH, Tozzo V, Higgins JM, Ranganath R. Set Norm and Equivariant Skip Connections: Putting the Deep in Deep Sets. *arXiv*. Preprint posted online July 14, 2022:arXiv:2206.11925. doi:10.48550/arXiv.2206.11925

29. DenAdel A, Hughes M, Thoutam A, et al. Evaluating the role of pretraining dataset size and diversity on single-cell foundation model performance. Nat Methods. 2026;23(7):1447–1457. doi:10.1038/s41592-026-03120-y

30. Hoffbrand’s Essential Haematology, 9th Edition | Wiley. Wiley.com. Accessed December 3, 2026. https://www.wiley.com/en-ie/hoffbrand's-essential-haematology-9th-edition-p-9781394168170

31. Lee J, Lee Y, Kim J, Kosiorek AR, Choi S, Teh YW. Set Transformer: A Framework for Attention-based Permutation-Invariant Neural Networks. arXiv. Preprint posted online May 26, 2019:arXiv:1810.00825. doi:10.48550/arXiv.1810.00825

32. Viswanath S, Madhu H, Bhaskar D, et al. HiPoNet: A Multi-View Simplicial Complex Network for High Dimensional Point-Cloud and Single-Cell Data. arXiv. Preprint posted online May 26, 2025:arXiv:2502.07746. doi:10.48550/arXiv.2502.07746

33. Devlin J, Chang MW, Lee K, Toutanova K. BERT: Pre-training of Deep Bidirectional Transformers for Language Understanding. arXiv. Preprint posted online May 24, 2019:arXiv:1810.04805. doi:10.48550/arXiv.1810.04805

34. Cui H, Wang C, Maan H, et al. scGPT: toward building a foundation model for single-cell multi-omics using generative AI. Nat Methods. 2024;21(8):1470–1480. doi:10.1038/s41592-024-02201-0

35. Zhang F, Deltadahl S, Delouee ML, et al. Embedding-Based Federated Learning with Runtime Governance for Iron Deficiency Prediction. arXiv. Preprint posted online June 19, 2026:arXiv:2605.21563. doi:10.48550/arXiv.2605.21563

36. Arulkumaran N, Dewar F, Ambler G, et al. Systematic review, meta-analysis, and meta-regression of the association of serial leukocyte counts in critically ill patients and mortality. Ann Intensive Care. 2026;16:100054. doi:10.1016/j.aicoj.2026.100054

37. Nguyen M, Stiel L, Guilloteau A, et al. Leukocyte cell population data in patients with cardiac surgery and cardiopulmonary bypass: A potential readily available tool to monitor immunity. Front Immunol. 2022;13:1101937. doi:10.3389/fimmu.2022.1101937

38. Ma Y, Xie H, Li N. Development, temporal validation, and external validation at a separate center of a prediction model for grade 3 or higher hematologic toxicity during the first chemotherapy cycle in patients with solid tumors. Front Pharmacol. 2026;17. doi:10.3389/fphar.2026.1967765

39. Park SH, Kim HK, Jeong J, et al. Cell Population Data from the Beckman Coulter DxH800 and HPC from the Sysmex XN Hematology Analyzer in Predicting Hematopoietic Stem Cell Mobilization: A Comparative Study. Indian J Hematol Blood Transfus. Published online February 16, 2026. doi:10.1007/s12288-026-02334-6

