## Supplementary File 1 for "A foundation model for generalizable hematologic embeddings of the complete blood count"

*Correspondence: Brody H Foy, [brodyfoy@uw.edu](mailto:brodyfoy@uw.edu). University of Washington Medical Center, 1959 NE Pacific St, Seattle, WA, USA. 98195

**SUPPLEMENTAL FILE 1**

Contents

Supplementary Table 1-5

Supplementary Figure 1

Note: Due to size, Supplementary Tables 1-2 are included in separate excel files.

Supplementary Table 3: Diagnosis codes

| **Outcome** | **ICD9** | **ICD10** |
| --- | --- | --- |
| **Cancer** | 140; 141; 142; 143; 144; 145; 146; 147; 148; 149; 150; 151; 152; 153; 154; 155; 156; 157; 158; 159; 160; 161; 162; 163; 164; 165; 166; 167; 168; 169; 170; 171; 172; 173; 174; 175; 176; 177; 178; 179; 180; 181; 182; 183; 184; 185; 186; 187; 188; 189; 190; 191; 192; 193; 194; 195; 196; 197; 198; 199; 200; 201; 202; 203; 204; 205; 206; 207; 208; 230; 231; 232; 233; 234; 235; 236; 237; 238.4; 238.7; 238.79 | C00; C01; C02; C03; C04; C05; C06; C07; C08; C09; C10; C11; C12; C13; C14; C15; C16; C17; C18; C19; C20; C21; C22; C23; C24; C25; C26; C30; C31; C32; C33; C34; C37; C38; C39; C40; C41; C43; C45; C46; C47; C48; C49; C50; C51; C52; C53; C54; C55; C56; C57; C58; C60; C61; C62; C63; C64; C65; C66; C67; C68; C69; C70; C71; C72; C73; C74; C75; C76; C77; C78; C79; C7A; C7B; C80; C81; C82; C83; C84; C85; C86; C88; C90; C91; C92; C93; C94; C95; C96; D00; D01; D02; D03; D04; D05; D06; D07; D37; D38; D39; D40; D41; D42; D43; D44; D45; D46; D47 |
| **Anemia** | 280 | D50; D64 |
| **MACE** | 410; 428; 431; 432; 433; 434; 436 | I21; I50; I61; I62; I63; I64 |

*Legend:* MA*CE: major adverse cardiovascular events.*

Supplementary Table 4. Downstream model performance on hyperparameter tuning

| **Downstream model configuration** | **Train MSE** | **Validation MSE** | **Test MSE** |
| --- | --- | --- | --- |
| **lr1e-5_bs32_l1** | 0.1302 | 0.1508 | 0.1567 |
| **lr1e-5_bs16_l1** | 0.1347 | 0.1511 | 0.1578 |
| **lr1e-5_bs32_l2** | 0.1321 | 0.1522 | 0.1597 |
| **lr1e-5_bs16_l2** | 0.1317 | 0.1525 | 0.1588 |
| **lr1e-6_bs16_l1** | 0.1449 | 0.1543 | 0.1609 |
| **lr1e-6_bs16_l2** | 0.1393 | 0.1548 | 0.1597 |
| **lr1e-5_bs16_l3** | 0.1363 | 0.1562 | 0.1632 |
| **lr1e-5_bs32_l3** | 0.1388 | 0.1563 | 0.1636 |
| **lr1e-6_bs16_l3** | 0.1394 | 0.1567 | 0.1639 |
| **lr1e-6_bs32_l2** | 0.1449 | 0.1571 | 0.1610 |
| **lr1e-6_bs32_l1** | 0.1501 | 0.1574 | 0.1632 |
| **lr1e-6_bs32_l3** | 0.1454 | 0.1577 | 0.1674 |

Supplementary Table 5. Downstream prediction sample size

|  | **Outcome** | **Train N** | **Validation N** | **Test N** |
| --- | --- | --- | --- | --- |
|  | **Next marker prediction** | | | |
| **WNR** | wbc | 57,194 | 7,124 | 7,097 |
|  | rbc | 61,385 | 7,657 | 7,599 |
|  | plt | 64,473 | 8,064 | 7,961 |
|  | rdwcv | 61,392 | 7,662 | 7,602 |
|  | tneut | 27,043 | 3,398 | 3,393 |
|  | lymph | 27,152 | 3,410 | 3,403 |
|  | monoc | 27,152 | 3,410 | 3,403 |
|  | baso | 27,152 | 3,410 | 3,403 |
|  | eos | 27,152 | 3,410 | 3,403 |
|  | img | 27,152 | 3,410 | 3,403 |
|  | **Current marker prediction** | | | |
|  | retic | 1,956 | 254 | 245 |
|  | ferritin | 15,426 | 1,919 | 1,974 |
|  | crp | 9,230 | 1,117 | 1,170 |
|  | esr | 5,214 | 619 | 655 |
|  | ldh | 14,144 | 1,792 | 1,743 |
|  | tbili | 85,204 | 10,693 | 10,662 |
|  | ast | 82,572 | 10,385 | 10,336 |
|  | alt | 82,424 | 10,368 | 10,314 |
|  | alb | 86,849 | 10,869 | 10,857 |
|  | cre | 123,196 | 15,393 | 15,385 |
|  | glu | 122,948 | 15,385 | 15,364 |
|  | **Prognostic outcomes** | | | |
|  | IP admission | 11,467 | 1,409 | 1,394 |
|  | Mortality | 11,191 | 1,314 | 1,389 |
|  | Cancer | 20,205 | 2,507 | 2,658 |
|  | Anemia | 20,348 | 2,524 | 2,625 |
|  | MACE | 22,281 | 2,767 | 2,905 |
|  | Blood culture | 19,569 | 2,452 | 2,417 |
|  | Urine culture | 6,420 | 784 | 759 |
| **WDF** | **Next marker prediction** | | | |
|  | wbc | 27,727 | 3,515 | 3,468 |
|  | rbc | 31,283 | 3,941 | 3,921 |
|  | plt | 34,449 | 4,307 | 4,293 |
|  | rdwcv | 31,285 | 3,943 | 3,922 |
|  | tneut | 26,966 | 3,447 | 3,388 |
|  | lymph | 27,070 | 3,459 | 3,402 |
|  | monoc | 27,070 | 3,459 | 3,402 |
|  | baso | 27,070 | 3,459 | 3,402 |
|  | eos | 27,070 | 3,459 | 3,402 |
|  | img | 27,070 | 3,459 | 3,402 |
|  | **Current marker prediction** | | | |
|  | retic | 1,332 | 161 | 178 |
|  | ferritin | 9,118 | 1,178 | 1,212 |
|  | crp | 7,228 | 939 | 913 |
|  | esr | 4,151 | 527 | 520 |
|  | ldh | 12,841 | 1,628 | 1,577 |
|  | tbili | 60,957 | 7,581 | 7,532 |
|  | ast | 58,931 | 7,326 | 7,277 |
|  | alt | 58,829 | 7,315 | 7,261 |
|  | alb | 62,242 | 7,763 | 7,713 |
|  | cre | 71,725 | 8,965 | 8,931 |
|  | glu | 71,477 | 8,937 | 8,903 |
|  | **Prognostic outcomes** | | | |
|  | IP admission | 10,360 | 1,313 | 1,310 |
|  | Mortality | 6,978 | 818 | 826 |
|  | Cancer | 12,467 | 1,554 | 1,562 |
|  | Anemia | 12,495 | 1,549 | 1,555 |
|  | MACE | 13,706 | 1,726 | 1,704 |
|  | Blood culture | 12,552 | 1,526 | 1,587 |
|  | Urine culture | 4,219 | 549 | 548 |

*Legend: wbc:white cell count; rbc: red cell count; plt: platelet count; rdw: red cell distribution width; tneut: absolute neutrophil count; lymph: absolute lymphocyte count; monoc: absolute monocyte count; baso: absolute basophil count; eos: absolute eosinophil count; img: immature granulocyte count; retic: reticulocyte count; fer: ferritin; crp: C-reactive protein; esr: erythrocyte sedimentation rate; ldh: lactate dehydrogenase; tbili: total bilirubin; ast: aspartate aminotransferase; alt: alanine aminotransferase; alb: albumin; cre: creatinine; glu: glucose.*

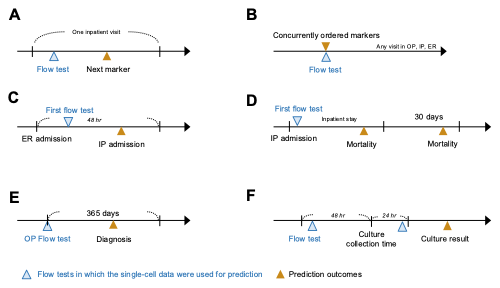

Supplementary Figure 1. Overview of study design and prediction tasks. A. Predicting the value of next markers in the same inpatient encounter. B. Prediction of concurrent non-complete blood count (non-CBC) laboratory markers ordered under the same test order identifier, using all flow tests, including in OP, IP, and ER. C. Prediction of inpatient admission within 48 hours following ER presentation. D. Prediction of 30-day mortality among inpatient encounters. E. Prediction of 1-year incident disease using outpatient flow tests. For each patient, the earliest flow test within the prediction window was selected. Outcomes included cancer, iron deficiency anemia, and major adverse cardiovascular events. F. Prediction of blood and urine culture results using flow tests obtained within 48 hours before or 24 hours after culture collection. For all outcome, flow test timestamps were defined by result reporting time. For panel E, analyses were restricted to one flow test per patient per outcome. For all other tasks, all eligible flow tests were included, allowing multiple flow tests per patient.

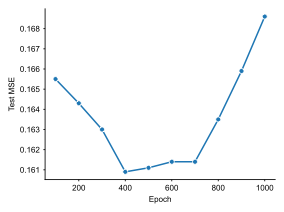

Supplementary Figure 2. Model performance with against foundation model training epoch, using WDF, data, $\lambda_{\mathrm{CLS}}$=$1.0\times{10}^{-4}$, and $r$ =1. Test mean squared error (MSE) represents error of predicting the next white cell count.
